# Sampling strategies for observational studies using big data: An empirical evaluation of COVID-19 vaccination research in the NHS England Secure Data Environment

**DOI:** 10.64898/2026.12.11.26370238

**Authors:** Arun Karthikeyan Suseeladevi, Venexia Walker, Samantha Ip, Rachel Denholm, Spiros Denaxas, Thomas Bolton, William Whiteley, Angela Wood, Jonathan A C Sterne, the CVD-COVID-UK/COVID-IMPACT Consortium

## Abstract

**Background:** Very large datasets derived from routinely collected electronic health records were made available in the UK during the pandemic for COVID-19 research. However, statistical analyses of such datasets may entail substantial computational costs or not be feasible in standard computing environments.

**Methods:** We examined the impact of randomly sampling people who did not experience the outcome event on the precision of log hazard ratios (HRs) estimated using age-sex and maximally adjusted Cox models with inverse probability weights accounting for the sampling using published associations of COVID-19 vaccination with incidence of pulmonary embolism (PE) and portal vein thrombosis (PVT). We created datasets including all people with and 0·001%, 0·01%, 0·1%, 1%, 10%, 20% or 50% randomly sampled subsets of people without the outcome. We estimated the ratio of the between sample standard deviation (SD) for different sampling fractions versus 20% and calculated geometric mean (GM) HRs and 95% CIs.

**Results:** Analyses included 38,744,170 (PE:6495; PVT:115) and 7,418,770 (PE:5650; PVT:45) people aged <70 and ≥70 years who received COVID-19 vaccines. Datasets ranged from 6,435 to 19,375,110 people. Between-sample SDs decreased with increasing sampling fraction and number of outcomes and were generally larger in maximally adjusted analyses. GM HRs and 95% CIs were close to those from the largest datasets (sampling fractions ≥20%) when sampling fractions were ≥1%. For example, the maximally adjusted GM HR (95% CI) for PE in weeks 1-4 after ChAdOx1-S was consistently 0·94 (0·85,1·05) for sampling fractions ≥1% (N=393,430; ratio without:with PE=64). Conclusion: COVID-19 research often requires analysis of very large datasets. Outcome-based sampling produced HRs similar to those from the largest datasets analysed while substantially reducing dataset size and improving computational efficiency. Researchers should use sampling fractions that achieve ratios of people without:with the outcome ≥10, with larger fractions for models including many covariates or rare outcomes.

**Research in context:** *Evidence before this study:* We searched PubMed from database inception to 4 December 2026 for studies evaluating sampling strategies in observational research. Search terms included combinations of terms relating to outcome-dependent sampling, case-control and case-cohort designs, sampling fractions, statistical efficiency, precision, variance, computational costs and observational epidemiology. We also examined reference lists of relevant publications and conducted supplementary searches for key methodological studies. Established case-control theory suggests that increasing the number of non-cases beyond approximately ten per case provides diminishing gains in statistical efficiency. More recently, empirical research has demonstrated that sampling approaches, can reduce computational time and memory requirements in large-scale epidemiological analyses. However, evidence remains limited on the optimal sampling fractions when retaining all individuals with the outcome and randomly sampling those without the outcome, particularly in different settings, such as rare and common outcomes or for different model adjustments.

*Added value of this study:* We evaluate outcome-based sampling combined with inverse probability weighting as a strategy for reducing dataset size in Cox proportional hazards analyses. Using national COVID-19 vaccination data from over 46 million vaccinated people in England, we investigated how different sampling fractions of people without the outcome affected hazard ratio estimates and their precision. We examined both a relatively common outcome (pulmonary embolism) and a rare outcome (portal vein thrombosis), across age-sex adjusted and maximally adjusted models.

*Implications of all the available evidence:* Our findings demonstrate that substantial reductions in dataset size can be achieved while producing estimates that are very similar to those obtained from much larger datasets. In most situations, sampling fractions of at least 1% yielded stable hazard ratio estimates, reducing analytical datasets from many millions of people to a fraction of their original size. We further provide practical guidance on how sampling fractions should be chosen according to outcome frequency and model complexity.

## Introduction

In March 2020, the UK Secretary of State for Health and Social Care issued directions enabling organisations to use confidential patient information for the purposes of protecting public health, providing healthcare services to the public, and monitoring and managing the COVID-19 outbreak and incidents of exposure. As a result, national linked electronic health record (EHR) data for England, including primary care, were made available within secure research environments for approved research and public health analyses. The resulting observational studies on the impact of COVID-19 disease and interventions for prevention and treatment offered improved generalisability and statistical precision and played an important role in informing policy. (1,2)

Computational costs – the computing resource, including time and memory, needed to complete a task - increase with increasing sample size. This becomes particularly relevant in a pandemic setting where time may be limited, and large numbers of people may be using computing resource simultaneously to generate policy relevant evidence. Although Secure Data Environments (SDEs) provide substantial computational resources and access to specialised software packages, working with datasets of this scale can still present practical computational challenges. Specifically, loading entire datasets into memory and performing analyses on the full population may not always be feasible. Studies have addressed the issue of computational cost by using sampling approaches to achieve computational efficiency. (3,4) For example, fitting Cox models to a dataset that includes all people with and a 10% random subset of people without the outcome event, with analyses incorporating inverse probability weighting (IPW) and robust standard errors (SEs) to account for the sampling. However, it remains unclear if such approaches cause a loss of precision compared with analyses based on the whole dataset. Here, we examine the impact of sampling different fractions of people without the outcome event on the precision of hazard ratios (HRs) from Cox models, using data from Whiteley et al as a case study. (3)

## Methods

### Study design

Whiteley et al compared the incidence of major venous, arterial, and thrombocytopenic events after versus before or without COVID-19 vaccination. (3) They included all people with and a 10% random subset of people without the outcome event. We repeated their primary analysis for two outcomes: pulmonary embolism (PE; common outcome) and portal vein thrombosis (PVT; rare outcome). We examined the impact of sampling different fractions (0·001%, 0·01%, 0·1%, 1%, 10%, 20%, and 50%) of people without the outcome event. It was not computationally feasible to fit even the unadjusted model using sampling fractions greater than 50%.

### Data sources

We accessed anonymised linked EHRs for England in the National Health Service (NHS) SDE, representing ∼96% of the English population. (1) Data were made available via the British Heart Foundation Data Science Centre’s CVD-COVID-UK/COVID-IMPACT Consortium. They included primary care data from General Practice Extraction Service (GPES) data for Pandemic Planning and Research (GDPPR) linked to secondary care data from Hospital Episode Statistics Admitted Patient Care (HES APC) and Secondary Uses Services (SUS), Second Generation Surveillance System (SGSS) COVID-19 testing data, COVID-19 vaccination data (NHS England Immunisation Management System), national community drug dispensing data (NHS BSA Dispensed Medicines from 2018), and the Office of National Statistics (ONS) Death Registry. The computational infrastructure available is described in **Supplementary Text 1**.

### Statistical methods

We followed people from 8th December 2020, when the UK vaccination program began, to 18th March 2021, when the European Medical Agency started vaccine-induced immune thrombotic thrombocytopenia surveillance. To be eligible for this study, people had to be aged ≥18, alive and registered with an English general practice that participated in the GDPPR extract on 8th December 2020. People were considered exposed on the day they received a first dose of either the ChAdOx1-S or BNT162b2 vaccine. Outcomes were defined using the earliest of a SNOMED-CT code in primary care; a hospital admission with an ICD-10 code in primary position; or death with an ICD-10 code as the primary cause.

Cox models were fitted with a calendar time scale with 8th December 2020 as the origin. We estimated HRs and 95% confidence intervals (95% CIs) for follow-up after, versus before or without, COVID-19 vaccination, splitting follow-up into weeks 1-4 and ≥5 weeks after COVID-19 vaccination. We conducted analyses separately in people <70 and ≥70 years old. For each outcome, we estimated HRs adjusting for: (i) age and sex; and (ii) variables including age, age squared, sex, ethnicity, deprivation, and smoking, plus further covariates reflecting medical history that were previously selected using backward selection by Whiteley et al (**Supplementary Text 2**). (3)

For each outcome and sampling fractions 0·001%, 0·01%, 0·1%, 1%, and 10%, we created 50 unique datasets including all people with the outcome event and a randomly sampled subset of people without the outcome event. For each outcome and sampling fractions 20% and 50%, we created 5 unique datasets including all people with the outcome event and a randomly sampled subset of people without the outcome event due to resource constraints. This repeated sampling allowed us to obtain more stable estimates. We accounted for the sampling by using IPW and deriving CIs using robust SEs. (2,5,6) It was not possible to run all analyses (particularly those in the larger <70 years old group) using the largest sampling fraction (50%), or to run analyses without random sampling, due to resource constraints. We therefore consider the 20% sampling fraction as our ‘best estimate’.

For each sampling fraction, we derived the ratio of people without:with the outcome. For case-control studies, increasing the control to case ratio up to 10:1 generally increases statistical precision (i.e., smaller within-sample SE). (7) The sampling fraction that achieves this ratio depends on the number of outcomes in the analysis dataset. We calculated the ratio of mean within-sample SE for each sampling fraction compared with the 20% sampling fraction and examined how this changed with ratio of people without:with the outcome.

For each sampling fraction, we estimated the between sample SD in the log HRs as follows:

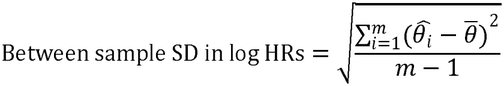

where 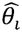 is the estimated log HR from the *i*_*th*_ sample,

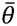 is the mean log HR across samples and *m* is the number of samples.

To examine the impact of the sampling fraction on the between sample SD in log HRs, we calculated the ratio of between sample SDs in log HRs for each sampling fraction compared with the 20% sampling fraction. A between sample SD in log HR of approximately 0·0026 or less ensures that 95% of estimated log HRs from sampled datasets are within 0·01 of the log HR in the full dataset. This difference is considered negligible, as it is unlikely to affect the reported HRs when rounded to two decimal places.

To examine the impact of the sampling fraction on the precision of estimates, we calculated GM HRs and 95% CI for each sampling fraction and examined the displacement of GM HR estimates from the largest available sampling fraction (20%). For the 1% and 10% sampling fractions, we performed sensitivity analyses without IPW. All analyses were performed according to a pre-specified analysis plan published on GitHub (https://github.com/BHFDSC/CCU002_05), along with our code.

## Results

### Pulmonary embolism

For small sampling fractions, maximally adjusted models failed to converge in some samples due to co-linearity in the covariates. For large sampling fractions, some models did not run due to insufficient computer memory. Consequently, we report between-sample SDs in log HRs and GM HRs for fewer than 50 unique datasets for sampling fractions of ≤10% and fewer than five unique datasets for the sampling fractions 20% and 50% in these cases (**Supplementary Tables 2 and 3**).

### People aged <70 years

Among the 38,744,170 people aged <70 years, there were 6,050 PE outcomes in analyses of ChAdOx1-S (515 and 135 respectively during weeks 1-4 and ≥5 after ChAdOx1) and 5,845 in analyses of BNT162b2 (305 and 140 respectively during weeks 1-4 and ≥5 after BNT162b2). For analyses of ChAdOx1-S the sample sizes analysed [ratio of people without:with the outcome] ranged from 6,435 [0·06] (0·001% sampling fraction) to 19,375,110 [3,203] (50% sampling fraction) (**Table 1**). The corresponding sample sizes and ratios of people without:with the outcome were similar for BNT162b2.

**Table 1:** Geometric mean hazard ratios and 95% confidence intervals for pulmonary embolism (PE), between-sample standard deviations in log HRs and ratios of people without:with the outcome sampled, according to the fraction of those without PE sampled, for people aged <70 years (N = 38,744,170), for ChAdOx1-S (6050 PE events) and BNT162b2 (5845 PE events). Analyses were based on 50 unique datasets for sampling fractions of 10% or less, and on 5 unique datasets for sampling fractions 20% and 50%.

| Proportion of people without PE sampled |  |  | 0·001% | 0·01% | 0·1% | 1% | 10% | 20% | 50% |
|---|---|---|---|---|---|---|---|---|---|
| ChAdOx1-S |  |  |  |  |  |  |  |  |  |
| Sample size |  |  | 6,435 | 9,920 | 44,785 | 393,430 | 3,879,860 | 7,753,675 | 19,375,110 |
| Ratio of people without:with PE |  |  | 0·06 | 0·6 | 6 | 64 | 641 | 1281 | 3203 |
| Weeks 1-4 (515 PE events) | Age-sex adjusted | Between-sample SD in log HRs | 0·1587 | 0·037 | 0·0132 | 0·0032 | 0·0012 | 0·0004 | 0·0003 |
|  |  | Ratio of between sample SDs* | 369·1 | 86·1 | 30·8 | 7·5 | 2·9 | 1 | 0·7 |
|  |  | GM HR (GM 95% CI) | 1·38(1·02,1·87) | 1·29(1·13,1·48) | 1·28(1·15,1·43) | 1·28(1·15,1·43) | 1·28(1·15,1·43) | 1·28(1·15,1·43) | 1·28(1·15,1·43) |
|  | Maximally adjusted | Between-sample SD in log HRs | † | 0·0785 | 0·0351 | 0·0094 | 0·0032 | 0·0026 | ‡ |
|  |  | Ratio of between sample SDs* | † | 29·9 | 13·3 | 3·6 | 1·2 | 1 | ‡ |
|  |  | GM HR (GM 95% CI) | † | 0·94(0·79,1·11) | 0·94(0·84,1·06) | 0·94(0·85,1·05) | 0·94(0·85,1·05) | 0·94(0·85,1·05) | ‡ |
| Weeks ≥5 (135 PE events) | Age-sex adjusted | Between-sample SD in log HRs | 0·4347 | 0·0745 | 0·0266 | 0·0069 | 0·0025 | 0·0011 | 0.0008 |
|  |  | Ratio of between sample SDs* | 384·3 | 65·8 | 23·6 | 6·1 | 2·2 | 1 | 0·7 |
|  |  | GM HR (GM 95% CI) | 1·94(1·04,3·6) | 1·63(1·26,2·13) | 1·63(1·34,1·98) | 1·62(1·34,1·96) | 1·62(1·34,1·96) | 1·62(1·34,1·96) | 1·62(1·34,1·96) |
|  | Maximally adjusted | Between-sample SD in log HRs | † | 0·1752 | 0·0703 | 0·0193 | 0·0082 | 0·0065 | ‡ |
|  |  | Ratio of between sample SDs* | † | 27·1 | 10·9 | 3 | 1·3 | 1 | ‡ |
|  |  | GM HR (GM 95% CI) | † | 0·97(0·7,1·35) | 0·96(0·77,1·20) | 0·95(0·78,1·15) | 0·95(0·78,1·14) | 0·95(0·78,1·15) | ‡ |
| BNT162b2 |  |  |  |  |  |  |  |  |  |
| Sample size |  |  | 6,235 | 9,720 | 44,585 | 393,230 | 3,879,680 | 7,753,510 | 19,375,010 |
| Ratio of people without:with PE |  |  | 0·1 | 0·7 | 7 | 66 | 663 | 1325 | 3313 |
| Weeks 1-4 (305 PE events) | Age-sex adjusted | Between-sample SD in log HRs | 0·1738 | 0·0438 | 0·0161 | 0·0056 | 0·0017 | 0·0016 | 0·0008 |
|  |  | Ratio of between sample SDs* | 107·4 | 27·1 | 9·9 | 3·5 | 1 | 1 | 0·5 |
|  |  | GM HR (GM 95% CI) | 1·03(0·72,1·48) | 0·98(0·83,1·14) | 0·98(0·87,1·11) | 0·99(0·87,1·11) | 0·99(0·87,1·11) | 0·99(0·88,1·11) | 0·99(0·87,1·11) |
|  | Maximally adjusted | Between-sample SD in log HRs | † | 0·1077 | 0·0394 | 0·0108 | 0·0034 | 0·0039 | ‡ |
|  |  | Ratio of between sample SDs* | † | 27·7 | 10·1 | 2·8 | 0·9 | 1 | ‡ |
|  |  | GM HR (GM 95% CI) | † | 0·79(0·64,0·96) | 0·78(0·68,0·90) | 0·78(0·69,0·88) | 0·78(0·69,0·88) | 0·78(0·69,0·88) | ‡ |
| Weeks ≥5 (140 PE events) | Age-sex adjusted | Between-sample SD in log HRs | 0·2392 | 0·0715 | 0·0299 | 0·0086 | 0·0029 | 0·0018 | 0·0009 |
|  |  | Ratio of between sample SDs* | 131·9 | 39·4 | 16·5 | 4·8 | 1·6 | 1 | 0·5 |
|  |  | GM HR (GM 95% CI) | 0·92(0·53,1·60) | 0·87(0·69,1·11) | 0·88(0·74,1·06) | 0·89(0·74,1·06) | 0·89(0·75,1·06) | 0·89(0·75,1·06) | 0·89(0·75,1·06) |
|  | Maximally adjusted | Between-sample SD in log HRs | † | 0·1709 | 0·0675 | 0·0211 | 0·0057 | 0·0046 | ‡ |
|  |  | Ratio of between sample SDs* | † | 36.9 | 14.5 | 4.5 | 1.2 | 1 | ‡ |
|  |  | GM HR (GM 95% CI) | † | 0·72(0·54,0·97) | 0·71(0·58,0·87) | 0·71(0·60,0·85) | 0·71(0·60,0·85) | 0·72(0·60,0·85) | ‡ |

SD: standard deviation; GM: geometric mean; HR: hazard ratio; CI: confidence interval. \* Ratio of between sample SDs in log HRs for the given sampling fraction : 20% sampling fraction; † No estimate provided because model failed to converge. ‡ No estimate provided because of insufficient memory.

**Table 2:** Geometric mean hazard ratios and 95% confidence intervals for pulmonary embolism (PE), between-sample standard deviations in log HRs and ratios of people without:with the outcome sampled, according to the fraction of those without PE sampled, for people aged ≥70 years (N = 7,418,770), for ChAdOx1-S (4215 PE events) and BNT162b2 (4510 PE events). Analyses were based on 50 unique datasets for sampling fractions of 10% or less, and on 5 unique datasets for sampling fractions 20% and 50%.

| Proportion of people without PE sampled |  |  | 0·001% | 0·01% | 0·1% | 1% | 10% | 20% | 50% |
|---|---|---|---|---|---|---|---|---|---|
| ChAdOx1-S |  |  |  |  |  |  |  |  |  |
| Sample size |  |  | 4,290 | 4,955 | 11,630 | 78,360 | 745,670 | 1,487,125 | 3,711,495 |
| Ratio of people without:with PE |  |  | 0·02 | 0·2 | 2 | 18 | 176 | 352 | 880 |
| Weeks 1-4 (690 PE events) | Age-sex adjusted models | Between-sample SD in log HRs | 0·8672 | 0·1039 | 0·0297 | 0·0129 | 0·0031 | 0·0020 | 0·0005 |
|  |  | Ratio of between sample SDs* | 432·5 | 51·8 | 14·8 | 6·4 | 1·5 | 1 | 0·2 |
|  |  | GM HR (GM 95% CI) | 0·44(0·21,0·89) | 0·59(0·47,0·74) | 0·60(0·53,0·69) | 0·60(0·54,0·68) | 0·60(0·54,0·68) | 0·61(0·54,0·68) | 0·60(0·54,0·68) |
|  | Maximally adjusted models | Between-sample SD in log HRs | † | 0·2218 | 0·0467 | 0·0158 | 0·0039 | 0·0037 | 0·0022 |
|  |  | Ratio of between sample SDs* | † | 60·4 | 12·7 | 4·3 | 1·1 | 1 | 0·6 |
|  |  | GM HR (GM 95% CI) | † | 0·53(0·41,0·69) | 0·54(0·47,0·62) | 0·54(0·47,0·62) | 0·54(0·48,0·61) | 0·54(0·48,0·61) | 0·54(0·48,0·61) |
| Weeks ≥5 (455 PE events) | Age-sex adjusted models | Between-sample SD in log HRs | 1·3229 | 0·1543 | 0·0489 | 0·0207 | 0·0046 | 0·0025 | 0·0007 |
|  |  | Ratio of between sample SDs* | 531·3 | 62 | 19·6 | 8·3 | 1·9 | 1 | 0·3 |
|  |  | GM HR (GM 95% CI) | 0·38(0·12,1·16) | 0·53(0·37,0·74) | 0·54(0·45,0·64) | 0·54(0·46,0·62) | 0·54(0·46,0·62) | 0·54(0·46,0·62) | 0·54(0·46,0·62) |
|  | Maximally adjusted models | Between-sample SD in log HRs | † | 0·3256 | 0·0769 | 0·0281 | 0·0065 | 0·0063 | 0·0032 |
|  |  | Ratio of between sample SDs* | † | 51·9 | 12·2 | 4·5 | 1 | 1 | 0·5 |
|  |  | GM HR (GM 95% CI) | † | 0·43(0·28,0·66) | 0·45(0·36,0·55) | 0·45(0·39,0·53) | 0·45(0·39,0·53) | 0·45(0·39,0·53) | 0·45(0·39,0·53) |
| BNT162b2 |  |  |  |  |  |  |  |  |  |
| Sample size |  |  | 4,585 | 5,250 | 11,925 | 78,655 | 745,935 | 1,487,360 | 3,711,640 |
| Ratio of people without:with PE |  |  | 0·02 | 0·2 | 2 | 16 | 164 | 329 | 822 |
| Weeks 1-4 (620 PE events) | Age-sex adjusted models | Between-sample SD in log HRs | 0·4254 | 0·0734 | 0·0205 | 0·008 | 0·0023 | 0·0016 | 0·001 |
|  |  | Ratio of between sample SDs* | 264·4 | 45·6 | 12·7 | 5 | 1·4 | 1 | 0·6 |
|  |  | GM HR (GM 95% CI) | 0·43(0·25,0·73) | 0·52(0·43,0·63) | 0·53(0·47,0·59) | 0·53(0·48,0·58) | 0·53(0·48,0·58) | 0·53(0·48,0·58) | 0·53(0·48,0·58) |
|  | Maximally adjusted models | Between-sample SD in log HRs | † | † | 0·0321 | 0·0117 | 0·0032 | 0·0017 | 0·0014 |
|  |  | Ratio of between sample SDs* | † | † | 18·7 | 6·8 | 1·9 | 1 | 0·8 |
|  |  | GM HR (GM 95% CI) | † | † | 0·53(0·47,0·60) | 0·54(0·48,0·60) | 0·54(0·49,0·60) | 0·54(0·48,0·60) | 0·54(0·49,0·60) |
| Weeks ≥5 (815 PE events) | Age-sex adjusted models | Between-sample SD in log HRs | 0·753 | 0·1356 | 0·0341 | 0·013 | 0·0038 | 0·0018 | 0·0012 |
|  |  | Ratio of between sample SDs* | 417·7 | 75·2 | 18·9 | 7·2 | 2·1 | 1 | 0·6 |
|  |  | GM HR (GM 95% CI) | 0·34(0·15,0·81) | 0·44(0·33,0·58) | 0·45(0·39,0·52) | 0·45(0·40,0·51) | 0·45(0·40,0·51) | 0·45(0·40,0·50) | 0·45(0·4,0·51) |
|  | Maximally adjusted models | Between-sample SD in log HRs | † | † | 0·048 | 0·0171 | 0·0053 | 0·0024 | 0·0025 |
|  |  | Ratio of between sample SDs* | † | † | 20·1 | 7·2 | 2·2 | 1 | 1·1 |
|  |  | GM HR (GM 95% CI) | † | † | 0·44(0·37,0·52) | 0·44(0·39,0·50) | 0·44(0·39,0·50) | 0·44(0·39,0·50) | 0·45(0·39,0·50) |

SD: standard deviation; GM: geometric mean; HR: hazard ratio; CI: confidence interval. \* Ratio of the between sample SD in log HRs for the given sampling fraction : 20% sampling fraction; † No estimate provided because model failed to converge. ‡ No estimate provided because of insufficient memory.

The between-sample SDs in log HRs were inversely associated with the sampling fraction (**Table 1**). They were also smaller for weeks 1-4 (more outcome events) than weeks ≥5 (fewer outcome events) and were generally at least twice as big in maximally adjusted analyses compared with age-sex adjusted analyses. For example, between-sample SDs in log HRs for weeks 1-4 after ChAdOx1-S declined from 0·037 (0·01% sampling fraction) to 0·0004 (20% sampling fraction) in the age-sex adjusted analyses and from 0·0785 (0·01% sampling fraction) to 0·0026 (20% sampling fraction) in the maximally adjusted analyses. Similarly, between-sample SDs in log HRs for weeks ≥5 after ChAdOx1-S declined from 0·0745 (0·01% sampling fraction) to 0·0011 (20% sampling fraction) in the age-sex adjusted analyses and from 0·1752 (0·01% sampling fraction) to 0·0065 (20% sampling fraction) in the maximally adjusted analyses. The between-sample SDs in log HRs followed a similar pattern in the analyses of BNT162b2. The between-sample SDs in log HRs were consistently less than 0·0026 (i.e., negligible difference) for sampling fractions of 20% (ratio of people without:with PE; ChAdOx1-S = 1281, BNT162b2 = 1325) or greater for age-sex adjusted log HRs. The between-sample SDs in log HRs were not consistently less than 0·0026 for the maximally adjusted log HRs.

For weeks 1-4 after ChAdOx1-S, the maximum ratios of the between-sample SDs in log HRs versus the 20% sampling fraction were 369·1 (0·001% sampling fraction) for the age-sex adjusted model and 29·9 (0·01% sampling fraction) for the maximally adjusted model (**Table 1**). For weeks 1-4 after BNT162b2, the maximum ratios of the between-sample SDs in log HRs versus the 20% sampling fraction were 107·4 (0·001% sampling fraction) for the age-sex adjusted model and 27·7 (0·01% sampling fraction) for the maximally adjusted model. The corresponding values for weeks ≥5 were similar to those for weeks 1-4.

The age-sex adjusted GM HR (GM 95% CI) for weeks 1-4 after ChAdOx1-S was consistently 1·28 (1·15,1·43) for sampling fractions of 0·1% or greater (ratio of people without:with PE = 6), while the maximally adjusted GM HR (GM 95% CI) was consistently 0·94 (0·85,1·05) for sampling fractions of 1% or greater (ratio of people without:with PE = 64) and consistent within 0·01 (0·94 (0·84,1·06)) for the 0·1% sampling fraction (ratio of people without:with PE = 6). The age-sex adjusted GM HR (GM 95% CI) for weeks ≥5 after ChAdOx1-S was consistently 1·62 (1·34,1·96) for sampling fractions of 1% or greater (ratio of people without:with PE = 64). The maximally adjusted GM HRs (GM 95% CI) for weeks ≥5 after ChAdOx1-S were consistent to within 0·01 (all were either 0·95 (0·78,1·15) or 0·95 (0·78,1·14)) for sampling fractions of 1% or greater (ratio of people without:with PE = 64). For BNT162b2, the GM HRs (GM 95% CIs) showed similar patterns.

### People aged ≥70 years

Among the 7,418,770 people aged ≥70 years, the total number of PE outcome events was 4,215 in analyses of ChAdOx1-S (690 and 455 respectively during weeks 1-4 and ≥5 after ChAdOx1) and 4,510 in analyses of BNT162b2 (620 and 815 respectively during weeks 1-4 and ≥5 after BNT162b2). For analyses of ChAdOx1-S the sample sizes analysed [ratios of people without:with the outcome] ranged from 4,289 [0·02] (0·001% sampling fraction) to 3,711,495 [880] (50% sampling fraction) (**Table 1**). The corresponding sample sizes and ratios of people without:with the outcome were similar for BNT162b2.

The between-sample SDs in log HRs for every sampling fraction were again inversely associated with the sampling fraction, but differences in between-sample SDs for the age-sex adjusted versus the maximally adjusted analyses were smaller than for the analyses of people aged <70 years. For example, between-sample SDs in log HRs for weeks 1-4 after ChAdOx1-S, for the 1% sampling fraction (ratio of people without:with PE = 18), were 0·0129 for the age-sex adjusted log HRs and 0·0158 for the maximally adjusted log HRs. Similarly, between-sample SDs in log HRs for weeks ≥5 after ChAdOx1-S for the 1% sampling fraction (ratio of people without:with PE = 18) were 0·0207 for the age-sex adjusted log HRs and 0·0281 for the maximally adjusted log HRs. The corresponding between-sample SDs in log HRs followed a similar pattern for the analyses of BNT162b2. The between-sample SDs in log HRs were consistently less than 0·0026 (i.e., negligible difference) for sampling fractions of 20% or greater (ratio of people without:with PE = 352) for the age-sex adjusted log HRs. The between-sample SDs in log HRs were not consistently less than 0·0026 for the maximally adjusted log HRs.

For weeks 1-4 after ChAdOx1-S, the maximum ratios of the between-sample SDs in log HRs versus the 20% sampling fraction were 432·5 (0·001% sampling fraction) for the age-sex adjusted model and 60·4 (0·01% sampling fraction) for the maximally adjusted model. For weeks 1-4 after BNT162b2, the maximum ratios of the between-sample SDs in log HRs versus the 20% sampling fraction were 264·4 (0·001% sampling fraction) for the age-sex adjusted model and 18·7 (0·1% sampling fraction) for the maximally adjusted model. The corresponding values for weeks ≥5 after both ChAdOx1-S and BNT162b2 were broadly similar.

The age-sex adjusted GM HR (GM 95% CI) for weeks 1-4 after ChAdOx1-S were consistent to within 0·01 for sampling fractions of 0·1% (ratio of people without:with PE = 18) or greater (0·60 (0·54,0·68)). The corresponding maximally adjusted GM HR (GM 95% CI) was consistently 0·54 (0·48,0·61) for sampling fractions of 1% (ratio of people without:with PE = 18) or greater. The age-sex and maximally adjusted GM HRs (GM 95% CIs) for weeks ≥5 after ChAdOx1-S were consistent to within 0·01 for sampling fractions of 0·1% (ratio of people without:with PE = 2) or greater for weeks 1-4 (0·54 (0·46,0·62)) and 1% (ratio of people without:with PE = 18) or greater for weeks ≥5 (0·45 (0·39,0·53)). The GM HRs (GM 95% CIs) showed a similar pattern after BNT162b2 with age-sex adjusted GM HRs (GM 95% CIs) consistent to within 0·01 for sampling fractions of 0·1% (ratio of people without:with PE = 2) or greater (0·53(0·48,0·58)) and maximally adjusted GM HRs (GM 95% CIs) consistent to within 0·01 for sampling fractions of 1% (ratio of people without:with PE = 16) or greater.

### Portal vein thrombosis following vaccination

We also conducted analyses of PVT following ChAdOx1-S and BNT162b2 in people aged <70 years (**Supplementary Table 4**) and aged ≥70 years (**Supplementary Table 5**). The patterns for the between-sample SD in log HRs were similar to those for PE (inversely associated with the sampling fraction), although higher sampling fractions were required to reach the threshold of 0·0026 (i.e., negligible difference). The between-sample SD was less than or close to 0·0026 for sampling fractions of 10% (ratio of people without:with PVT; ChAdOx1-S = 35,545, BNT162b2 = 36,551) in people aged <70 years and for sampling fractions of 20% (ratio of people without:with PVT; ChAdOx1-S = 42,393, BNT162b2 = 46,367) in people aged ≥70 years. The GM HRs (GM 95% CIs) were consistent to within 0·01 for sampling fractions of ≥0·1% (ratio of people without:with PVT; ChAdOx1-S = 355, BNT162b2 = 366) for weeks 1-4 and for sampling fractions of ≥1% (ratio of people without:with PVT; ChAdOx1-S = 3,555, BNT162b2 = 3,655) for weeks ≥5 in age-sex adjusted models in people aged <70 years. However, for the maximally adjusted models, the GM HRs (GM 95% CIs) were consistent to within 0·01 for sampling fractions of ≥20% (ratio of people without:with PVT; ChAdOx1-S = 71,096, BNT162b2 = 73,102). The GM HRs (GM 95% CIs) followed a similar pattern in people aged ≥70 years.

### Sensitivity analysis

The GM HRs (GM 95% CIs) following COVID-19 vaccination for PE (**Supplementary Table 6**) and PVT (**Supplementary Table 7**) with and without IPW were similar, for the 1% and 10% sampling fractions we examined. Estimates following COVID-19 vaccination for PE without IPW are not provided for the maximally adjusted model with 10% sampling due as the results are no longer accessible to us.

## Discussion

Research on the prevention, treatment and impact of COVID-19 often uses very large datasets. Sampling people without the outcome then using IPW based on the known sampling fraction produced estimated log HRs close to those in the largest datasets analysed, while substantially reducing dataset size and improving computational efficiency. These approaches made population-scale studies of COVID-19 and vaccination feasible. Optimal choice of sampling fraction depends on the number of outcome events in the whole dataset and within each exposure group, the number of covariates, and the acceptability of differences between the estimated log HR in the subsampled dataset and the whole dataset. While the GM HR and 95% CI reached consistent values relatively quickly (usually at sampling fractions of 1%), we continued to observe improvements in the between-sample SD in log HRs as the sampling fraction and, correspondingly ratio of people without:with the outcome, increased. Between-sample SDs were notably greater for maximally-adjusted than age-sex adjusted models. Researchers employing outcome-based sampling for COVID-19 research, and beyond, should use the sampling fraction required to achieve a ratio of people without:with the outcome of ≥10, consistent with existing case-control theory. However, larger sampling fractions may be needed for models including large numbers of covariates, when studying rare outcomes, and to produce estimates close to those from the full dataset.

The sampling approach examined here draws on theory from case-control and case-cohort studies. (7,8) We sample all people with the outcome event and a random subset of people without the outcome event. However, because our approach is based on sampling a known fraction of people without the outcome from a known cohort of people who received COVID-19 vaccines, use of IPW allows modelling using time-to-event regression analyses with results corresponding to those in the whole cohort. The precision of time-to-event analyses is driven by the number of events and the resulting ratio of people without:with the outcome event. There is a substantial literature on the optimum number of controls per case with ten often cited as the point of diminishing returns. (9,10) Consistent with that literature, we found that GM HRs and 95% CIs were similar to those in the largest datasets when the ratio of people without:with the outcome event was ≥10. More generally, we found both consistent GM HRs and 95% CIs and low between-sample SD in log HRs for sampling fractions of ≥10%, which corresponds to a ratio of people without:with the outcome event of ≥165.

Our primary motivation for random sampling was the increased computational and carbon costs associated with population-wide EHR data and the fair usage of SDEs where finite computing resource is shared between users. (11) We therefore focused on reducing dataset size, while preserving statistical efficiency. This was particularly relevant for studies of COVID-19 vaccination, such as the exemplar used here, due to the widespread uptake. Increasingly this challenge has been recognised by others working with big data (12), yet much existing literature is focused on situations where the outcome or exposure is rare or expensive to measure, with the primary motivation of ensuring adequate representation of these variables within the sampled dataset. (13) Our approach can be extended to these other situations. For example, when exposure is rare, statistical efficiency might be further improved by selecting all exposed people and all people with the outcome, and random sample of unexposed people without the outcome.

Our study examines a wide range of sampling fractions, uses an empirical example focused on COVID-19 vaccination that incorporates complexity beyond what could have been simulated, and includes both a common and rare outcome. However, it is subject to limitations. Due to resource constraints, we executed a smaller number of replications for higher sampling fractions (50 unique datasets for sampling fractions <20%; five unique datasets otherwise) and could not produce estimates for an analysis without sampling. This may have underestimated variability with consequences for the GM HR and CI estimates. Furthermore, we did not examine more complex statistical models, such as those incorporating time-varying confounding. This study provides a foundation on which future research could explore these complexities. Finally, we did not directly measure computational resource consumption, such as CPU utilisation or energy use, and therefore could not quantify the potential savings of this approach. Future evaluations could incorporate these measures to quantify the efficiency and environmental benefits of sampling approaches compared with population-wide analyses.

As sample sizes for observational studies continue to grow, researchers should think critically about the efficiency of analytic approaches they use and aim to minimise the financial and climate costs of research. We have shown that in pandemic era studies using whole-population data to research the prevention, treatment and impact of COVID-19 disease, substantial efficiency gains were achieved through a sampling approach including all people with the outcome event and a random subset of people without the outcome event, with analyses using IPW and robust SEs to account for the sampling. We encourage the use of this and related approaches, to improve statistical efficiency and reduce computing costs.

**Figure 1.**
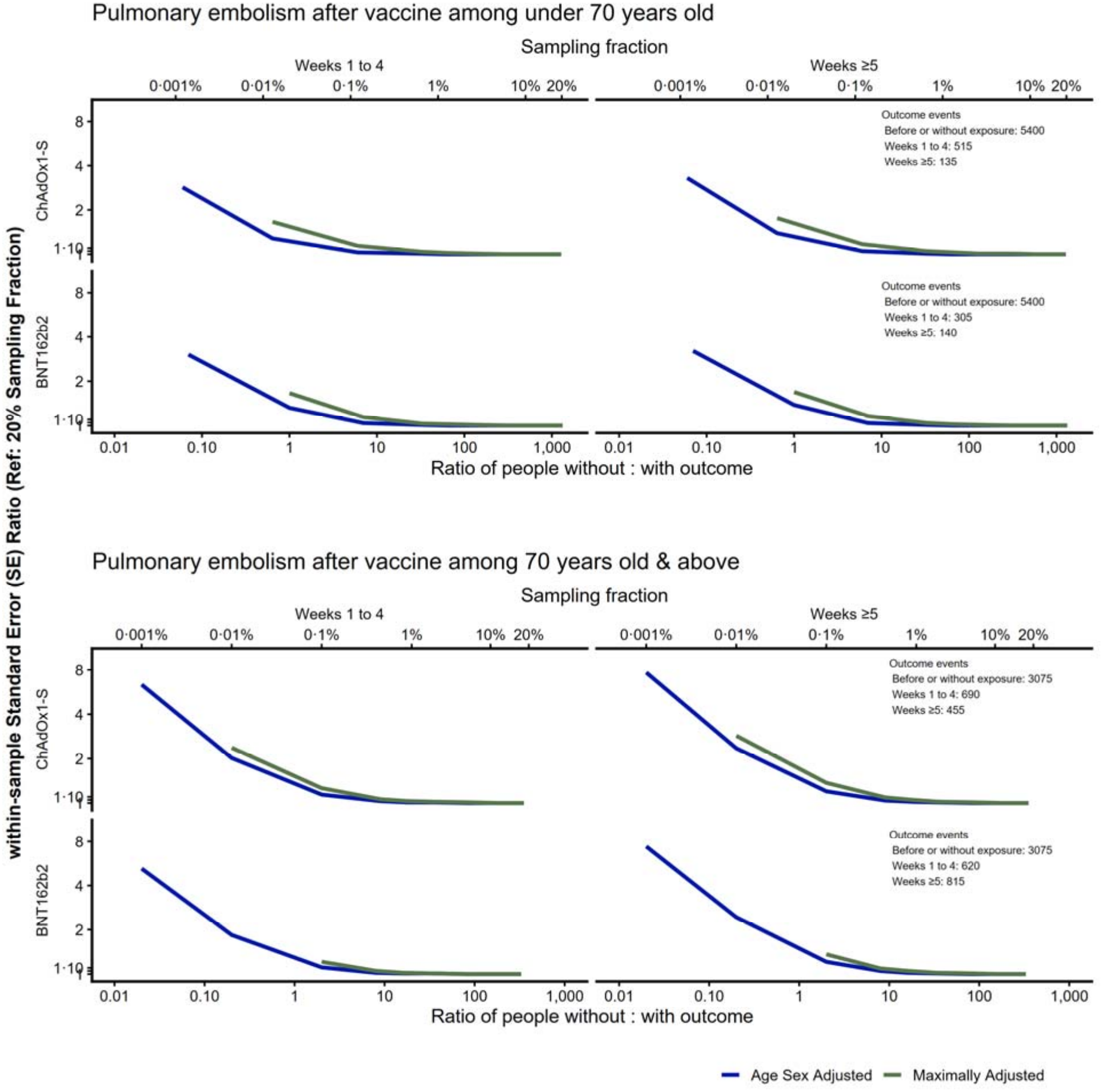
Ratio of standard errors of log(HR) at different ratios of people without:with outcome event up to the reference sampling fraction (20%) for the common outcome pulmonary embolism.

## Supporting information

RECORD checklist

## Ethical approval

The North East - Newcastle and North Tyneside 2 research ethics committee provided ethical approval for the CVD-COVID-UK/COVID-IMPACT research programme (REC No 20/NE/0161) to access, within secure trusted research environments, unconsented, whole-population, anonymised data from EHRs collected as part of patients’ routine healthcare

## Data availability

The data used in this study are available in NHS England’s Secure Data Environment (SDE) service for England, but as restrictions apply they are not publicly available (https://digital.nhs.uk/services/secure-data-environment-service). The CVD-COVID-UK/COVID-IMPACT research programme, led by the BHF Data Science Centre (https://bhfdatasciencecentre.org/), received approval to access data in NHS England’s SDE service for England from the Advisory Group for Data (AGD) (https://digital.nhs.uk/about-nhs-digital/corporate-information-and-documents/advisory-group-for-data) – formerly the Independent Group Advising on the Release of Data (IGARD) – via an application made in the Data Access Request Service (DARS) Online system (ref. DARS-NIC-381078-Y9C5K) (https://digital.nhs.uk/services/data-access-request-service-dars/dars-products-and-services). The CVD-COVID-UK/COVID-IMPACT Approvals & Oversight Board (https://bhfdatasciencecentre.org/areas/cvd-covid-uk-covid-impact/) subsequently granted approval to this project (CCU002_05) to access the data within NHS England’s SDE service for England. The anonymised data used in this study were made available to accredited researchers only. Those wishing to gain access to the data should follow the application process of the relevant national data custodian.

## Acknowledgements

The British Heart Foundation Data Science Centre (grant No SI/F/25/21170022, awarded to Health Data Research (HDR) UK) funded co-development (with NHS England) of the Secure Data Environment service for England, provision of anonymised, linked datasets, and data management and wrangling support, to coordinate national COVID-19 priority research via the BHF Data Science Centre’s CVD-COVID-UK/COVID-IMPACT consortium. Consortium partner organisations funded the time of contributing data analysts, biostatisticians, epidemiologists, and clinicians. This work used data provided by patients and collected by the NHS as part of their care and support. We would also like to acknowledge all data providers who make health relevant data available for research.

