## Supplementary material for "Sampling strategies for observational studies using big data: An empirical evaluation of COVID-19 vaccination research in the NHS England Secure Data Environment"

[Supplementary Table 4: Geometric mean hazard ratios and 95% confidence intervals for portal vein thrombosis (PVT), between-sample standard deviations in log HRs and ratios of people without:with the outcome sampled, according to the fraction of those without PVT sampled, for people aged < 70 years (N = 38,744,170), for ChAdOx1-S (110 PVT events) and BNT162b2 (105 PVT events). Analyses were based on 50 unique datasets for sampling fractions of 10% or less, and on 5 unique datasets for sampling fractions 20% and 50%.	6](#_Toc247192257)

### Supplementary Text

#### Supplementary Text 1: Available compute resource

The legacy NHS Digital Trusted Research Environment (NHSD TRE) used RStudio Workbench (version 1.4.1717-3). This was a dedicated instance supported directly by RStudio and required individual user licences. Users were limited to a maximum of two concurrent sessions, each with 64 GB RAM (128 GB total across both sessions). The Databricks spark.driver.maxResultSize parameter was set to 4 GB, which limited the actual size of objects that could be read into R from Databricks. Each user session had access to 96 CPU cores. The Disk storage scaled dynamically, providing additional storage as required.

The current NHS England Secure Data Environment (NHSE SDE) provides access to a Databricks Spark environment and an RStudio Server environment. The Databricks Spark environment is a multi-node cluster with a driver node providing 61 GB memory (8 cores), which can dynamically scale between 4 and 30 worker nodes, providing a total of 122-915 GB memory (16-120 cores), depending on the workload. The RStudio Server environment is a single-node cluster with a driver node providing 768 GB memory (96 cores).

The majority of our analyses were run using the legacy NHSD TRE.

#### Supplementary Text 2: Covariates in maximally adjusted hazard ratios

Our maximally adjusted hazard ratios were adjusted for age, age squared, sex, ethnicity, deprivation, and smoking. We also including the following covariates, selected by Whiteley et al using backward selection: for both sexes and age strata, previous diagnosis of cancer, number of unique diseases in the last year, surgery in the last year, obesity, liver disease; additionally for women aged <70, history of depression and total number of types of medication (by BNF chapters); additionally for men aged <70, history of SARS-CoV2 infection and thrombocytopenia; and additionally for men and women aged ≥70, chronic kidney disease and dementia. Venous events adjusted for: anticoagulant medication, combined oral contraceptive medication, hormone replacement therapy medication, history of PE or DVT, and history of coronavirus infection. Arterial thromboses adjusted for: diabetes, hypertension, smoking, antiplatelet medication, blood pressure lowering medication, lipid lowering medication, anticoagulant medication, history of stroke, and history of MI. All analyses stratified by region.

### Supplementary Tables

#### Supplementary Table 1: Covariate definitions from Whiteley et al study

| **Covariate** | **Data** | **Description** |
| --- | --- | --- |
| Sex | GDPPR, HES APC, HES OP, HES AE | Binary indicator for male or female (most recent record prior to index date and will initially select from primary care if possible) |
| Age | GDPPR, HES APC, HES OP, HES AE | Age in years calculated on index date (will initially select from primary care if possible) |
| Ethnicity | GDPPR, HES APC, HES OP, HES AE | Patient ethnicity (most recent record prior to index date and will initially select from primary care if possible) |
| Smoking status | GDPPR | Most recent smoking status (Smoker, Ex-smoker, Never-smoker) prior to index date |
| Ever AMI | GDPPR, HES APC | Binary indicator for acute myocardial infarction prior to index date, defined using condition only |
| Ever pulmonary embolism or DVT | GDPPR, HES APC | Binary indicator for pulmonary embolism or DVT prior to index date, defined using condition only |
| Ever ICVT | GDPPR, HES APC | Binary indicator for ICVT prior to index date, defined using condition only |
| Ever stroke | GDPPR, HES APC | Binary indicator for stroke (ischaemic stroke, intracranial haemorrhage, or stroke of unknown type) prior to index date, defined using condition only |
| Ever thrombophilia | GDPPR, HES APC | Binary indicator for thrombophilia prior to index date, defined using condition only |
| Ever thrombocytopenia | GDPPR, HES APC | Binary indicator for thrombocytopenia prior to index date, defined using condition only |
| Ever dementia | GDPPR, HES APC | Binary indicator for dementia prior to index date, defined using condition only |
| Ever liver disease | GDPPR, HES APC | Binary indicator for liver disease prior to index date, defined using condition only |
| Ever CKD | GDPPR, HES APC | Binary indicator for chronic kidney disease prior to index date, defined using condition only |
| Ever cancer | GDPPR, HES APC | Binary indicator for cancer prior to index date, defined using condition only |
| Surgery in the last year | HES APC | Binary indicator for major surgery within a year prior to index date, defined using condition only |
| Ever hypertension | GDPPR, PCM | Binary indicator for hypertension prior to index date, defined using either condition or drug use |
| Ever diabetes | GDPPR, HES APC, PCM | Binary indicator for diabetes prior to index date, defined using either condition or drug use |
| Ever obesity | GDPPR, HES APC | Binary indicator for obesity prior to index date, defined using either condition code or measurement |
| Ever depression | GDPPR, HES APC | Binary indicator for depression prior to index date, defined using condition only |
| Ever COPD | GDPPR, HES APC | Binary indicator for chronic obstructive pulmonary disease prior to index date, defined using condition only |
| Deprivation | IMD | Most recent decile of deprivation prior to index date, defined using IMD |
| Region | IMD | Most recent residence prior to index date (East of England, London, Midlands, NE and Yorkshire, North West, South East, South West, Scotland, Wales) |
| Antiplatelet drugs | PCM | Binary indicator for antiplatelet medication with at least one prescription within 3 months prior to index date, defined using drug use |
| Lipid lowering drugs | PCM | Binary indicator for lipid lowering medication with at least one prescription within 3 months prior to index date, defined using drug use |
| Anticoagulation drugs | PCM | Binary indicator for anticoagulation medication with at least one prescription within 3 months prior to index date, defined using drug use |
| COCP | PCM | Binary indicator for combines oral contraception pill with at least one prescription within 3 months prior to index date, defined using drug use |
| HRT | PCM | Binary indicator for hormone replacement therapy with at least one prescription within 3 months prior to index date, defined using drug use |
| Number of disorders | GDPPR | Number of consultations for different ailments/conditions/diseases in the year prior to index date |
| Ever other arterial embolism | GDPPR, HES APC | Binary indicator for arterial embolism prior to index date, defined using condition only |
| Ever DIC | GDPPR, HES APC | Binary indicator for disseminated intravascular coagulation prior to index date, defined using condition only |
| Ever mesenteric thrombus | GDPPR, HES APC | Binary indicator for mesenteric thrombus prior to index date, defined using condition only |
| Ever artery dissect | GDPPR, HES APC | Binary indicator for artery dissection prior to index date, defined using condition only |
| Ever life arrhythmia | GDPPR, HES APC | Binary indicator for life threatening arrhythmias prior to index date, defined using condition only |
| Ever cardiomyopathy | GDPPR, HES APC | Binary indicator for cardiomyopathy prior to index date, defined using condition only |
| Ever heart failure | GDPPR, HES APC | Binary indicator for heart failure prior to index date, defined using condition only |
| Ever pericarditis | GDPPR, HES APC | Binary indicator for pericarditis prior to index date, defined using condition only |
| Ever myocarditis | GDPPR, HES APC | Binary indicator for myocarditis prior to index date, defined using condition only |

PCM: Primary care medication

#### Supplementary Table 2: Number of models that converged at each sampling fraction for the common outcome pulmonary embolism (maximum = 50)

| Proportion of people without outcome sampled | | | 0·001% | 0·01% | 0·1% | 1% | 10% | 20% | 50% |
| --- | --- | --- | --- | --- | --- | --- | --- | --- | --- |
| Under 70 years old | ChAdOx1-S | Age-sex adj. model | 50 | 50 | 50 | 50 | 50 | 5 | 5 |
|  |  | Maximally adj. model | 0 | 50 | 50 | 50 | 50 | 4 | 0 |
|  | BNT162b2 | Age-sex adj. model | 50 | 50 | 50 | 50 | 50 | 5 | 5 |
|  |  | Maximally adj. model | 0 | 50 | 50 | 50 | 50 | 5 | 0 |
| 70 years old and above | ChAdOx1-S | Age-sex adj. model | 50 | 50 | 50 | 50 | 50 | 5 | 5 |
|  |  | Maximally adj. model | 0 | 42 | 50 | 50 | 50 | 5 | 5 |
|  | BNT162b2 | Age-sex adj. model | 50 | 50 | 50 | 50 | 50 | 5 | 5 |
|  |  | Maximally adj. model | 0 | 0 | 50 | 50 | 50 | 5 | 5 |

#### Supplementary Table 3: Number of models that converged at each sampling fraction for the rare outcome portal vein thrombosis (maximum = 50)

| Proportion of people without outcome sampled | | | 0·001% | 0·01% | 0·1% | 1% | 10% | 20% | 50% |
| --- | --- | --- | --- | --- | --- | --- | --- | --- | --- |
| Under 70 years old | ChAdOx1-S | Age-sex adj. model | 25 | 50 | 50 | 50 | 50 | 5 | 5 |
|  |  | Maximally adj. model | 0 | 44 | 50 | 50 | 50 | 5 | 0 |
|  | BNT162b2 | Age-sex adj. model | 25 | 50 | 50 | 50 | 50 | 5 | 5 |
|  |  | Maximally adj. model | 0 | 44 | 50 | 50 | 45 | 5 | 0 |
| 70 years old and above | ChAdOx1-S | Age-sex adj. model | 29 | 50 | 50 | 50 | 50 | 5 | 5 |
|  |  | Maximally adj. model | 0 | 0 | 50 | 50 | 50 | 5 | 5 |
|  | BNT162b2 | Age-sex adj. model | 25 | 50 | 50 | 50 | 50 | 5 | 5 |
|  |  | Maximally adj. model | 0 | 41 | 50 | 50 | 50 | 5 | 5 |

#### Supplementary Table 4: Geometric mean hazard ratios and 95% confidence intervals for portal vein thrombosis (PVT), between-sample standard deviations in log HRs and ratios of people without:with the outcome sampled, according to the fraction of those without PVT sampled, for people aged < 70 years (N = 38,744,170), for ChAdOx1-S (110 PVT events) and BNT162b2 (105 PVT events). Analyses were based on 50 unique datasets for sampling fractions of 10% or less, and on 5 unique datasets for sampling fractions 20% and 50%.

| Proportion of people without PVT sampled | | | 0·001% | 0·01% | 0·1% | 1% | 10% | 20% | 50% |
| --- | --- | --- | --- | --- | --- | --- | --- | --- | --- |
| ChAdOx1-S | | |  |  |  |  |  |  |  |
| Sample size |  |  | 495 | 3,985 | 38,850 | 387,550 | 3,874,515 | 7,748,920 | 19,372,140 |
| Ratio of people without : with PVT | | | 4 | 36 | 355 | 3555 | 35545 | 71090 | 177725 |
| Weeks 1-4 (<10 PVT events) | Age-sex adjusted models | Between-sample SD in log HRs | 0·21 | 0·0524 | 0·0162 | 0·0046 | 0·0017 | 0·0008 | 0·0005 |
|  |  | Ratio of between-sample SDs* | 247·8 | 61·9 | 19·1 | 5·4 | 2 | 1 | 0·6 |
|  |  | GM HR (GM 95% CI) | 1·69(0·67,4·28) | 1·56(0·70,3·45) | 1·56(0·72,3·40) | 1·56(0·72,3·39) | 1·56(0·72,3·39) | 1·56(0·72,3·39) | 1·56(0·72,3·39) |
|  | Maximally adjusted models | Between-sample SD in log HRs | † | 0·3225 | 0·0991 | 0·0359 | 0·0108 | 0·0065 | ‡ |
|  |  | Ratio of between-sample SDs* | † | 49·6 | 15·3 | 5·5 | 1·7 | 1 | ‡ |
|  |  | GM HR (GM 95% CI) | † | 0·95(0·35,2·64) | 0·99(0·43,2·25) | 0·99(0·45,2·17) | 1·00(0·39,2·53) | 1·00(0·37,2·68) | ‡ |
| Weeks ≥5 (<5 PVT events) | Age-sex adjusted models | Between-sample SD in log HRs | 0·4147 | 0·1175 | 0·0332 | 0·0141 | 0·003 | 0·0014 | 0·0005 |
|  |  | Ratio of between-sample SDs* | 294 | 83·3 | 23·5 | 10 | 2·1 | 1 | 0·3 |
|  |  | GM HR (GM 95% CI) | 2·08(0·36,11·90) | 2·01(0·51,7·89) | 2·00(0·53,7·58) | 1·99(0·53,7·51) | 1·99(0·53,7·51) | 1·99(0·53,7·52) | 1·99(0·53,7·52) |
|  | Maximally adjusted models | Between-sample SD in log HRs | † | 0·5486 | 0·2124 | 0·0822 | 0·0257 | 0·0157 | ‡ |
|  |  | Ratio of between-sample SDs* | † | 35·1 | 13·6 | 5·3 | 1·6 | 1 | ‡ |
|  |  | GM HR (GM 95% CI) | † | 0·95(0·14,6·37) | 0·98(0·22,4·31) | 0·95(0·24,3·80) | 0·97(0·18,5·32) | 0·97(0·15,6·15) | ‡ |
| BNT162b2 |  |  |  |  |  |  |  |  |  |
| Sample size |  |  | 495 | 3,980 | 38,850 | 387,545 | 3,874,510 | 7,748,920 | 19,372,140 |
| Ratio of people without : with PVT | | | 4 | 37 | 366 | 3655 | 36551 | 73102 | 182755 |
| Weeks 1-4 (<5 PVT events) | Age-sex adjusted models | Between-sample SD in log HRs | 0·1655 | 0·064 | 0·0196 | 0·0063 | 0·0020 | 0·0013 | 0·0007 |
|  |  | Ratio of between-sample SDs* | 131·7 | 50·9 | 15·6 | 5 | 1·6 | 1 | 0·5 |
|  |  | GM HR (GM 95% CI) | 0·42 (0·10,1·85) | 0·43(0·11,1·73) | 0·44(0·11,1·72) | 0·44(0·11,1·72) | 0·44(0·11,1·72) | 0·44(0·11,1·72) | 0·44(0·11,1·72) |
|  | Maximally adjusted models | Between-sample SD in log HRs | † | 0·3225 | 0·1077 | 0·0519 | 0·0158 | 0·0095 | ‡ |
|  |  | Ratio of between-sample SDs* | † | 34 | 11·3 | 5·5 | 1·7 | 1 | ‡ |
|  |  | GM HR (GM 95% CI) | † | 0·24(0·05,1·26) | 0·28(0·07,1·21) | 0·29(0·07,1·22) | 0·33(0·09,1·21) | 0·30(0·07,1·21) | ‡ |
| Weeks ≥5 (<10 PVT events) | Age-sex adjusted models | Between-sample SD in log HRs | 0·2534 | 0·0982 | 0·0318 | 0·0109 | 0·0029 | 0·0012 | 0·0011 |
|  |  | Ratio of between-sample SDs* | 218·1 | 84·5 | 27·4 | 9·4 | 2·5 | 1 | 0·9 |
|  |  | GM HR (GM 95% CI) | 2·97(0·93,9·52) | 2·90(1·18,7·11) | 2·86(1·20,6·81) | 2·84(1·20,6·76) | 2·84(1·20,6·75) | 2·84(1·20,6·76) | 2·84(1·20,6·75) |
|  | Maximally adjusted models | Between-sample SD in log HRs | † | 0·4658 | 0·1356 | 0·0637 | 0·0209 | 0·0151 | ‡ |
|  |  | Ratio of between-sample SDs* | † | 30·9 | 9 | 4·2 | 1·4 | 1 | ‡ |
|  |  | GM HR (GM 95% CI) | † | 2·43(0·68,8·69) | 2·27(0·84,6·11) | 2·22(0·88,5·64) | 2·22(0·89,5·52) | 2·23(0·90,5·54) | ‡ |
| SD: standard deviation; GM: geometric mean; HR: hazard ratio; CI: confidence interval. * Ratio of the between-sample SD in log HRs for the given sampling fraction : 20% sampling fraction; † No estimate provided because model failed to converge. ‡ No estimate provided because of insufficient memory. | | | | | | | | | |

#### Supplementary Table 5: Geometric mean hazard ratios and 95% confidence intervals for portal vein thrombosis (PVT), between-sample standard deviations in log HRs and ratios of people without:with the outcome sampled, according to the fraction of those without PVT sampled, for people aged 70 years and over (N = 7,418,770), for ChAdOx1-S (35 PVT events) and BNT162b2 (30 PVT events). Analyses were based on 50 unique datasets for sampling fractions of 10% or less, and on 5 unique datasets for sampling fractions 20% and 50%.

| Proportion of people without PVT sampled | | | 0·001% | 0·01% | 0·1% | 1% | 10% | 20% | 50% |
| --- | --- | --- | --- | --- | --- | --- | --- | --- | --- |
| ChAdOx1-S | | |  |  |  |  |  |  |  |
| Sample size | | | 110 | 775 | 7,455 | 74,220 | 741,910 | 1,483,780 | 3,709,405 |
| Ratio of people without :with PVT | | | 2 | 21 | 212 | 2120 | 21196 | 42393 | 105982 |
| Weeks 1-4 (5 PVT events) | Age-sex adjusted models | Between-sample SD in log HRs | 0·6269 | 0·1364 | 0·0443 | 0·0143 | 0·0036 | 0·0029 | 0·0012 |
|  |  | Ratio of between-sample SDs* | 214·8 | 46·7 | 15·2 | 4·9 | 1·2 | 1 | 0·4 |
|  |  | GM HR (GM 95% CI) | 0·36(0·01,20·0) | 0·65(0·09,4·51) | 0·67(0·10,4·28) | 0·67(0·10,4·27) | 0·67(0·10,4·26) | 0·67(0·10,4·26) | 0·67(0·10,4·26) |
|  | Maximally adjusted models | Between-sample SD in log HRs | † | 0·5958 | 0·1414 | 0·055 | 0·0154 | 0·0128 | 0·0055 |
|  |  | Ratio of between-sample SDs* | † | 46·4 | 11 | 4·3 | 1·2 | 1 | 0·4 |
|  |  | GM HR (GM 95% CI) | † | 0·57(0·03,12·54) | 0·58 (0·08,4·09) | 0·61(0·10,3·83) | 0·61(0·10,3·75) | 0·61(0·10,3·75) | 0·61(0·10,3·74) |
| Weeks ≥5 (<10 PVT events) | Age-sex adjusted models | Between-sample SD in log HRs | 0·795 | 0·2486 | 0·0668 | 0·0212 | 0·0053 | 0·0017 | 0·003 |
|  |  | Ratio of between-sample SDs* | 468·4 | 146·5 | 39·4 | 12·5 | 3·1 | 1 | 1·7 |
|  |  | GM HR (GM 95% CI) | 1·87(0·06,94·2) | 3·14(0·41,24·13) | 3·08(0·48,19·96) | 3·07(0·48,19·56) | 3·06(0·48,19·53) | 3·06(0·48,19·5) | 3·05(0·48,19·51) |
|  | Maximally adjusted models | Between-sample SD in log HRs | † | 0·4359 | 0·2195 | 0·0871 | 0·0203 | 0·0268 | 0·0112 |
|  |  | Ratio of between-sample SDs* | † | 16·3 | 8·2 | 3·3 | 0·8 | 1 | 0·4 |
|  |  | GM HR (GM 95% CI) | † | 6·24(0·08,490·3) | 2·83(0·36,22·15) | 2·7 (0·42,17·55) | 2·65(0·42,16·72) | 2·67(0·42,16·85) | 2·67(0·42,16·86) |
| BNT162b2 |  |  |  |  |  |  |  |  |  |
| Sample size |  |  | 105 | 775 | 7,450 | 74,220 | 741,905 | 1483,780 | 3,709,400 |
| Ratio of people without : with PVT | | | 2 | 23 | 232 | 2318 | 23184 | 46367 | 115918 |
| Weeks 1-4 (<5 PVT events) | Age-sex adjusted models | Between-sample SD in log HRs | 0·7029 | 0·1225 | 0·0356 | 0·0098 | 0·0036 | 0·0017 | 0·0009 |
|  |  | Ratio of between-sample SDs* | 421·5 | 73·5 | 21·4 | 5·9 | 2·2 | 1 | 0·5 |
|  |  | GM HR (GM 95% CI) | 0·38(0·03,4·37) | 0·41 (0·09,1·88) | 0·43 (0·10,1·86) | 0·43 (0·10,1·86) | 0·43 (0·10,1·87) | 0·43 (0·10,1·87) | 0·43 (0·10,1·87) |
|  | Maximally adjusted models | Between-sample SD in log HRs | † | 0·6269 | 0·1221 | 0·047 | 0·0129 | 0·0094 | 0·0051 |
|  |  | Ratio of between-sample SDs* | † | 66·9 | 13 | 5 | 1·4 | 1 | 0·5 |
|  |  | GM HR (GM 95% CI) | † | 0·29 (0·02,3·91) | 0·41 (0·08,2·04) | 0·42 (0·09,1·95) | 0·43 (0·09,1·94) | 0·43 (0·09,1·93) | 0·42 (0·09,1·93) |
| Weeks ≥5 (<10 PVT events) | Age-sex adjusted models | Between-sample SD in log HRs | 1·01 | 0·1723 | 0·0486 | 0·0178 | 0·0053 | 0·0029 | 0·0009 |
|  |  | Ratio of between-sample SDs* | 347·2 | 59·3 | 16·7 | 6·1 | 1·8 | 1 | 0·3 |
|  |  | GM HR (GM 95% CI) | 0·44(0·04,5·37) | 0·52 (0·16,1·67) | 0·55 (0·19,1·58) | 0·55 (0·19,1·57) | 0·55 (0·19,1·57) | 0·55 (0·19,1·57) | 0·55 (0·19,1·57) |
|  | Maximally adjusted models | Between-sample SD in log HRs | † | 0·8355 | 0·186 | 0·0557 | 0·0167 | 0·012 | 0·0078 |
|  |  | Ratio of between-sample SDs* | † | 69·9 | 15·6 | 4·7 | 1·4 | 1 | 0·7 |
|  |  | GM HR (GM 95% CI) | † | 0·32 (0·03,3·41) | 0·46 (0·14,1·50) | 0·48 (0·17,1·40) | 0·49 (0·17,1·40) | 0·49 (0·17,1·38) | 0·49 (0·17,1·39) |
| SD: standard deviation; GM: geometric mean; HR: hazard ratio; CI: confidence interval. * Ratio of the between-sample SD in log HRs for the given sampling fraction : 20% sampling fraction; † No estimate provided because model failed to converge. ‡ No estimate provided because of insufficient memory. | | | | | | | | | |

#### Supplementary Table 6: Geometric mean HR and 95% CIs at different ratios of people without: with the common outcome pulmonary embolism with and without inverse probability weighting (IPW)

| Proportion of people without outcome sampled | | | |  | 1% |  | 10% |
| --- | --- | --- | --- | --- | --- | --- | --- |
|  |  |  |  | With IPW | Without IPW | With IPW | Without IPW |
| Under 70 years old | ChAdOx1-S | 6050 outcome events | Sample size | 393,430 | | 3,879,860 | |
|  |  |  | RW:WO | 64 | | 641 | |
|  |  | Age-sex adj. model | Weeks 1-4 | 1·28 (1·15-1·43) | 1·28 (1·15-1·43) | 1·28 (1·15-1·43) | 1·28 (1·15-1·43) |
|  |  |  | Weeks ≥5 | 1·62 (1·34-1·96) | 1·62 (1·34-1·96) | 1·62 (1·34-1·96) | 1·62 (1·34-1·96) |
|  |  | Maximally adj. model | Weeks 1-4 | 0·94 (0·85-1·05) | 0·95 (0·86-1·06) | 0·94 (0·85-1·05) | ‡ |
|  |  |  | Weeks ≥5 | 0·95 (0·78-1·15) | 0·98 (0·81-1·18) | 0·95 (0·78-1·14) | ‡ |
|  | BNT162b2 | 5850 outcome events | Sample size |  | 393,230 |  | 3,879,680 |
|  |  |  | RW:WO |  | 66 |  | 663 |
|  |  | Age-sex adj. model | Weeks 1-4 | 0·99 (0·87-1·11) | 0·99 (0·87-1·11) | 0·99 (0·87-1·11) | 0·99 (0·87-1·11) |
|  |  |  | Weeks ≥5 | 0·89 (0·74-1·06) | 0·89 (0·75-1·06) | 0·89 (0·75-1·06) | 0·89 (0·75-1·06) |
|  |  | Maximally adj. model | Weeks 1-4 | 0·78 (0·69-0·88) | 0·79 (0·70-0·89) | 0·78 (0·69-0·88) | ‡ |
|  |  |  | Weeks ≥5 | 0·71 (0·60-0·85) | 0·72 (0·61-0·86) | 0·71 (0·60-0·85) | ‡ |
| 70 years old and above | ChAdOx1-S | 4215 outcome events | Sample size |  | 78,360 |  | 745,670 |
|  |  |  | RW:WO |  | 18 |  | 176 |
|  |  | Age-sex adj. model | Weeks 1-4 | 0·60 (0·54-0·68) | 0·61 (0·54-0·68) | 0·60 (0·54-0·68) | 0·61 (0·54-0·68) |
|  |  |  | Weeks ≥5 | 0·54 (0·46-0·63) | 0·54 (0·47-0·63) | 0·54 (0·46-0·62) | 0·54 (0·46-0·62) |
|  |  | Maximally adj. model | Weeks 1-4 | 0·54 (0·48-0·61) | 0·55 (0·49-0·62) | 0·54 (0·48-0·61) | ‡ |
|  |  |  | Weeks ≥5 | 0·45 (0·39-0·53) | 0·46 (0·40-0·54) | 0·45 (0·39-0·53) | ‡ |
|  | BNT162b2 | 4510 outcome events | Sample size |  | 78,655 |  | 745,935 |
|  |  |  | RW:WO |  | 16 |  | 164 |
|  |  | Age-sex adj. model | Weeks 1-4 | 0·53 (0·48-0·58) | 0·53 (0·48-0·58) | 0·53 (0·48-0·58) | 0·53 (0·48-0·58) |
|  |  |  | Weeks ≥5 | 0·45 (0·40-0·51) | 0·45 (0·40-0·51) | 0·45 (0·40-0·51) | 0·45 (0·40-0·51) |
|  |  | Maximally adj. model | Weeks 1-4 | 0·54 (0·48-0·60) | 0·54 (0·48-0·59) | 0·54 (0·49-0·60) | ‡ |
|  |  |  | Weeks ≥5 | 0·44 (0·39-0·50) | 0·45 (0·39-0·50) | 0·44 (0·39-0·50) | ‡ |

RW:WO = Ratio of people without : with outcome

‡ No estimate provided because of insufficient memory

#### Supplementary Table 7: Geometric mean HR and 95% CIs at different ratios of people without: with the rare outcome portal vein thrombosis with and without inverse probability weighting (IPW)

| Proportion of people without outcome sampled | | | |  | 1% |  | 10% |
| --- | --- | --- | --- | --- | --- | --- | --- |
|  |  |  |  | With IPW | Without IPW | With IPW | Without IPW |
| Under 70 years old | ChAdOx1-S | <113 outcome events | Sample size |  | 387,550 |  | 3,874,515 |
|  |  |  | RW:WO |  | 3,555 |  | 35,545 |
|  |  | Age-sex adj. model | Weeks 1-4 | 1·56 (0·72-3·39) | 1·56 (0·72-3·39) | 1·56 (0·72-3·39) | 1·56 (0·72-3·39) |
|  |  |  | Weeks ≥5 | 1·99 (0·53-7·51) | 1·99 (0·53-7·51) | 1·99 (0·53-7·51) | 1·99 (0·53-7·51) |
|  |  | Maximally adj. model | Weeks 1-4 | 0·99 (0·45-2·17) | 0·99 (0·46-2·17) | 1·00 (0·39-2·53) | 1·00 (0·41-2·42) |
|  |  |  | Weeks ≥5 | 0·95 (0·24-3·80) | 0·96 (0·24-3·81) | 0·97 (0·18-5·32) | 0·97 (0·20-4·81) |
|  | BNT162b2 | <113 outcome events | Sample size |  | 387,547 |  | 3,874,512 |
|  |  |  | RW:WO |  | 3,655 |  | 36,551 |
|  |  | Age-sex adj. model | Weeks 1-4 | 0·44 (0·11-1·72) | 0·44 (0·11-1·72) | 0·44 (0·11-1·72) | 0·44 (0·11-1·72) |
|  |  |  | Weeks ≥5 | 2·84 (1·20-6·76) | 2·84 (1·20-6·76) | 2·84 (1·20-6·75) | 2·84 (1·20-6·75) |
|  |  | Maximally adj. model | Weeks 1-4 | 0·29 (0·07-1·19) | 0·30 (0·07-1·19) | 0·33 (0·09-1·24) | 0·35 (0·10-1·27) |
|  |  |  | Weeks ≥5 | 2·22 (0·89-5·54) | 2·23 (0·90-5·54) | 2·05 (0·77-5·46) | 1·98 (0·72-5·49) |
| 70 years old and above | ChAdOx1-S | <43 outcome events | Sample size |  | 74,222 |  | 741,909 |
|  |  |  | RW:WO |  | 2,120 |  | 21,196 |
|  |  | Age-sex adj. model | Weeks 1-4 | 0·67 (0·10-4·27) | 0·67 (0·11-4·26) | 0·67 (0·10-4·26) | 0·67 (0·10-4·26) |
|  |  |  | Weeks ≥5 | 3·07 (0·48-19·56) | 3·07 (0·48-19·52) | 3·06 (0·48-19·53) | 3·06 (0·48-19·52) |
|  |  | Maximally adj. model | Weeks 1-4 | 0·61 (0·10-3·83) | 0·63 (0·11-3·71) | 0·61 (0·10-3·75) | 0·61 (0·10-3·73) |
|  |  |  | Weeks ≥5 | 2·70 (0·42-17·55) | 2·74 (0·44-17·16) | 2·65 (0·42-16·72) | 2·65 (0·42-16·67) |
|  | BNT162b2 | <38 outcomes events | Sample size |  | 74,219 |  | 741,906 |
|  |  |  | RW:WO |  | 2,318 |  | 23,184 |
|  |  | Age-sex adj. model | Weeks 1-4 | 0·43 (0·10-1·86) | 0·43 (0·10-1·86) | 0·43 (0·10-1·87) | 0·43 (0·10-1·87) |
|  |  |  | Weeks ≥5 | 0·55 (0·19-1·57) | 0·55 (0·19-1·57) | 0·55 (0·19-1·57) | 0·55 (0·19-1·57) |
|  |  | Maximally adj. model | Weeks 1-4 | 0·42 (0·09-1·95) | 0·43 (0·09-1·94) | 0·43 (0·09-1·94) | 0·43 (0·09-1·94) |
|  |  |  | Weeks ≥5 | 0·48 (0·17-1·40) | 0·48 (0·17-1·38) | 0·49 (0·17-1·40) | 0·49 (0·17-1·39) |

RW:WO = Ratio of people without : with outcome

### Supplementary Figures

#### Supplementary Figure 1. Ratio of standard errors of log(HR) at different ratios of people without: with outcome event up to the reference sampling fraction (20%) for the rare outcome portal vein thrombosis

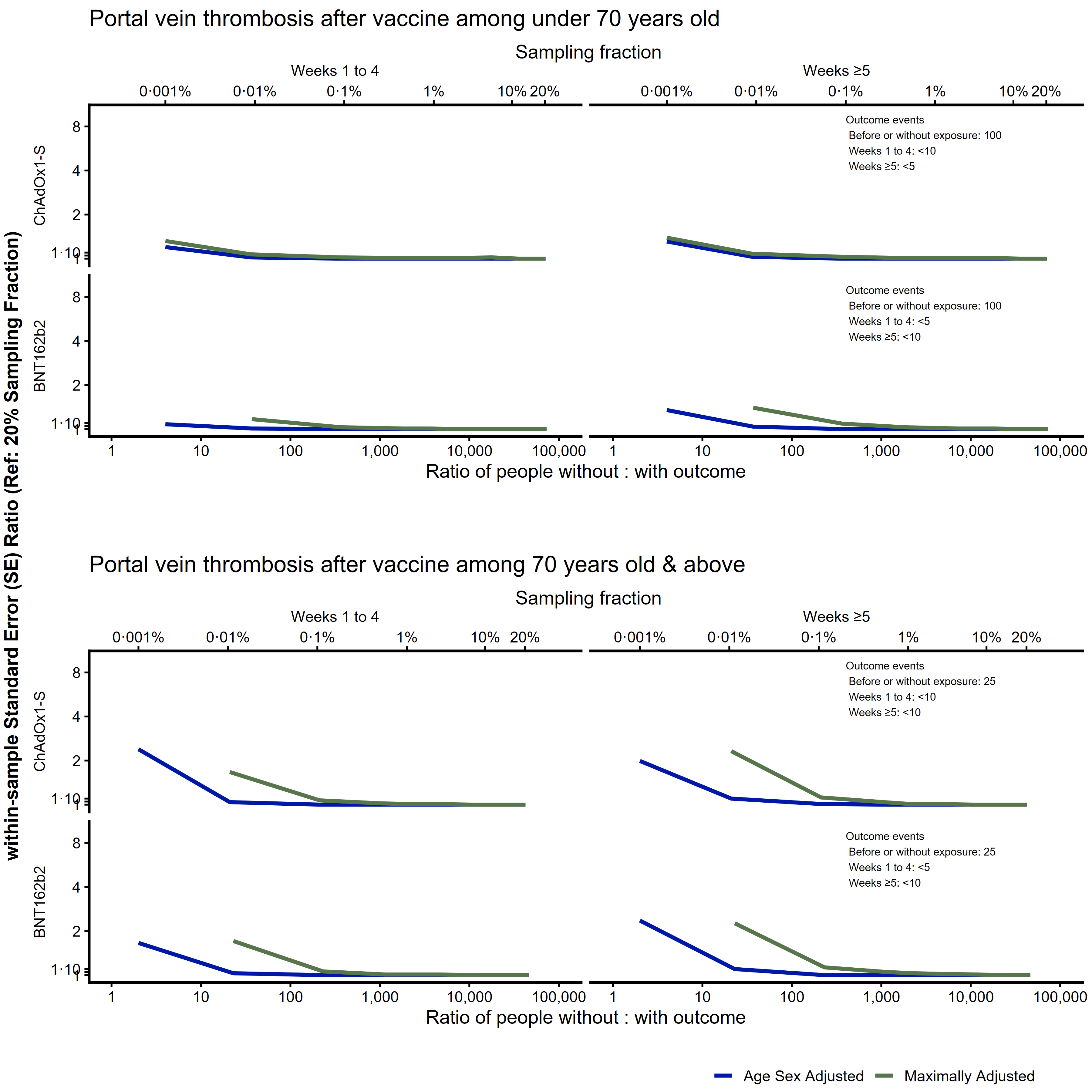

#### Supplementary Figure 2: Geometric mean HR and 95% CIs at different ratios of people without: with the common outcome pulmonary embolism with and without inverse probability weighting (IPW)

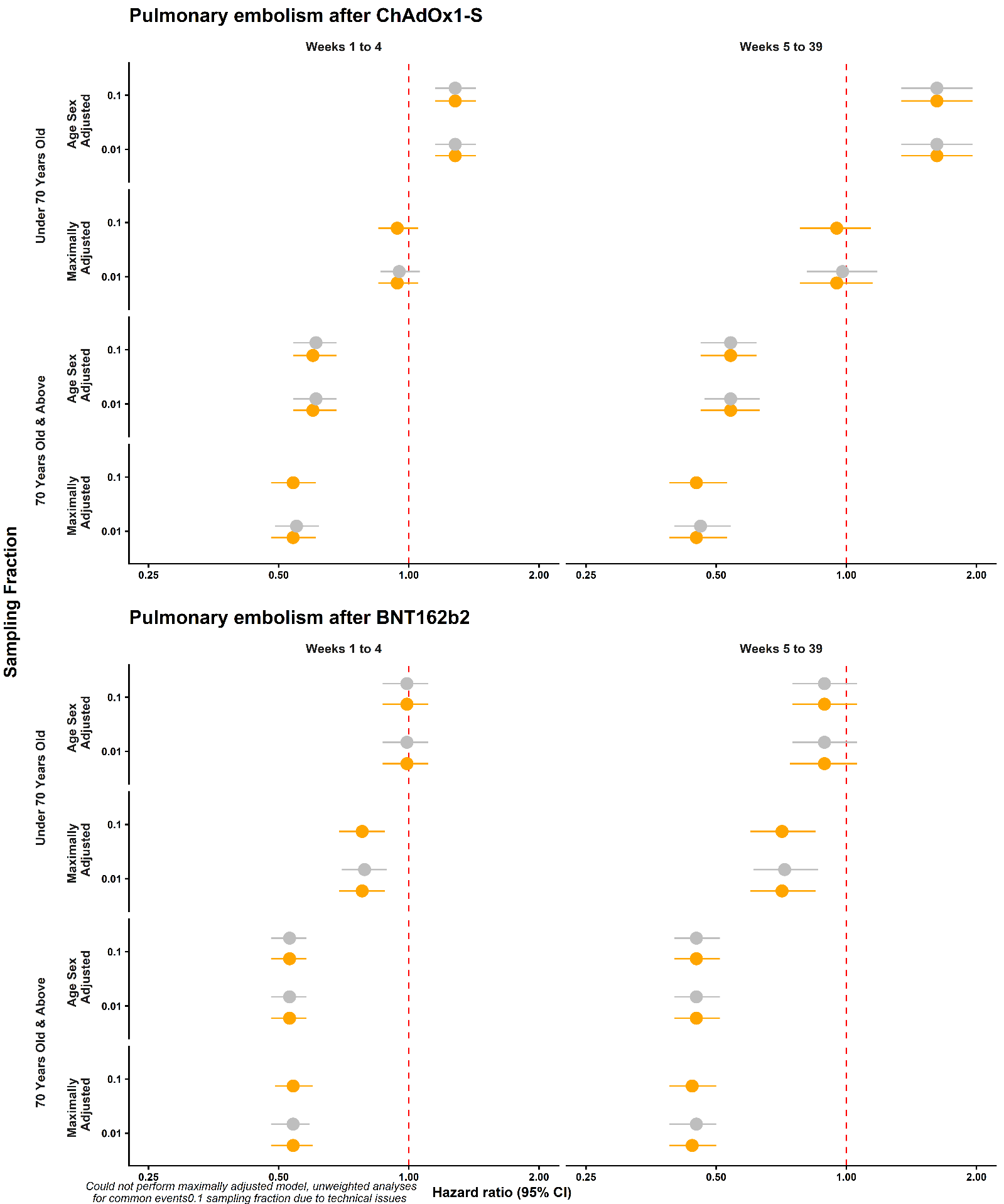

#### Supplementary Figure 3: Geometric mean HR and 95% CIs at different ratios of people without: with the rare outcome portal vein thrombosis with and without inverse probability weighting (IPW)

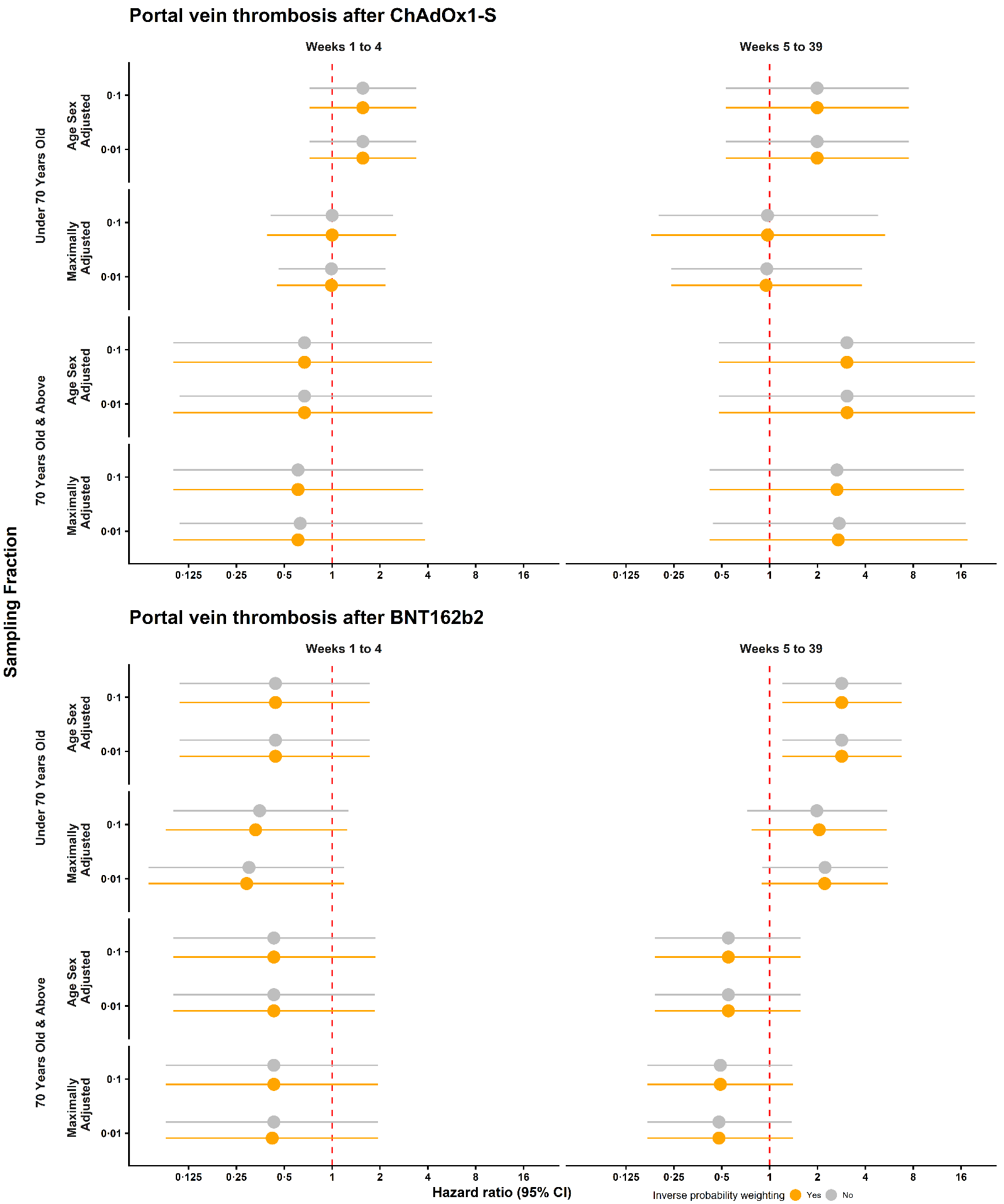
